# Validation of a Population-Based Laboratory Case-Finding Algorithm to Identify Incident Syphilis Cases in Manitoba, Canada

**DOI:** 10.64898/2026.12.21.26371057

**Authors:** Souradet Y. Shaw, Kevin John Friesen, Amanda Everton, Stephanie Melnychuk, Nathan C. Nickel, Derek Stein

## Abstract

**Background:** Administrative health data are frequently used to identify sexually transmitted infections (STIs), but their validity for syphilis remains poorly established. Laboratory-based approaches may provide improved case ascertainment.

**Methods:** We developed a population-based algorithm using serologic testing data from Cadham Provincial Laboratory in Manitoba, Canada, the lone public health laboratory responsible for syphilis testing in Manitoba. Incident syphilis cases were defined using treponemal and non-treponemal test results, titre dynamics, and longitudinal testing history. Algorithm validity was assessed through comparison of estimated incidence with published surveillance data. Analyses were performed at the Manitoba Centre for Health Policy.

**Results:** The algorithm reproduced known temporal trends, including marked increases beginning in the mid-2010s and peak incidence in 2019. Estimated incidence aligned closely with provincial and national surveillance data. Epidemiologic patterns, including increasing burden among females, were also captured.

**Conclusions:** Laboratory-based algorithms provide a valid and scalable approach to identifying incident syphilis cases. Validation using external epidemiologic consistency is a robust strategy when gold-standard data are unavailable.

**WHAT IS ALREADY KNOWN ON THIS TOPIC:**

- Administrative healthcare data are widely used for infectious disease surveillance, but diagnostic-code-based approaches have important limitations for identifying incident syphilis.
- Syphilis case ascertainment is particularly complex because interpretation depends on longitudinal serologic history, including seroconversion and changes in non-treponemal titres.
- Population-based validation studies of laboratory algorithms for incident syphilis remain limited.

**WHAT THIS STUDY ADDS:**

- Using comprehensive longitudinal testing data from Manitoba’s sole provincial syphilis testing laboratory, we developed a population-based algorithm to identify incident syphilis infections.
- Algorithm-derived estimates closely reproduced independently reported provincial case counts and major epidemiologic features of the Manitoba epidemic, including increasing incidence among females and marked socioeconomic inequalities.
- The algorithm performed less well for distinguishing cases that were likely infectious from those with unknown staging, identifying an important limitation of laboratory-only classification.

**HOW THIS STUDY MIGHT AFFECT RESEARCH, PRACTICE OR POLICY:**

- Validated laboratory case-finding algorithms can support STI surveillance and epidemiologic research where routinely collected longitudinal laboratory data are available.
- Linkage of algorithm-defined cases to population-based administrative health data can enable evaluation of determinants, inequities, healthcare use, and public health interventions.
- Future work should validate staging classifications against individual-level surveillance or clinical records and assess transferability in jurisdictions with different laboratory systems.

## Introduction

Syphilis has re-emerged as a major public health concern in Canada and globally, reversing decades of decline.^1,2^ Over the past decade, infectious syphilis rates have increased substantially across most Canadian jurisdictions, with pronounced increases in the central prairie provinces, including Manitoba. National surveillance data demonstrate rising incidence alongside important epidemiologic shifts, including increasing burden among females and re-emergence of congenital syphilis.^1,3^ Manitoba has led the nation in case counts and rates, with infectious syphilis cases increasing rapidly beginning in the mid-2010s and peaking at over 2,000 cases in 2019;^4^ expansion into heterosexual populations was detected as early as 2016 in Manitoba’s capital city of Winnipeg.^3^ These increases have been accompanied by sustained transmission and worsening perinatal outcomes.^5,6^

Administrative healthcare data are widely used for disease surveillance, but their validity for identifying sexually transmitted infections (STI) is poorly established.^7,8^ A systematic review found limited validation studies for syphilis, chlamydia, or gonorrhea using administrative data, with algorithms mostly reliant on International Classification of Diseases (ICD) coding.^9^ These limitations are particularly important for syphilis, where diagnosis and staging depends on interpretation of serologic testing over time. Syphilis progresses through clinical stages (primary, secondary, latent, and tertiary), and accurate classification requires interpretation of serial serologic results in conjunction with clinical history, prior treatment, and timing of exposure, making syphilis case ascertainment more complex.^10^ As opposed to ICD coding, laboratory-based approaches provide a biologically grounded alternative,^11^ with algorithms incorporating serologic data demonstrating high specificity for identifying incident infection.^12^

In infectious disease epidemiology, validation of surveillance approaches frequently relies on concordance with independent, external data sources. For example, STI-related surveillance derived from non-traditional data sources (e.g., internet search trends) have been validated through correlation with reported case data.^13^ Similarly, population-based HIV case-finding algorithms have been evaluated through concordance with linked laboratory, administrative, and surveillance datasets.^14^ Manitoba provides a uniquely advantageous setting for laboratory-based surveillance: Cadham Provincial Laboratory (CPL) tests all samples for syphilis in Manitoba, enabling population-based, comprehensive longitudinal data on testing. Prior work has demonstrated the utility of these data for understanding testing patterns and the epidemiology of STI.^15^ Manitoba offers the added advantage of linking laboratory data to other population-based routinely collected healthcare data, with the potential to examine individual-, systems-, and area-level determinants related to syphilis outcomes.^16^ Therefore, to fully optimize the use of these data sources to guide public health policy related to the control of syphilis in Manitoba, we developed a laboratory-based algorithm to identify incident syphilis cases and assessed its validity through comparison with officially published surveillance data.

## Methods

### Population Setting, Data Sources, & Study Design

Manitoba is a centrally-located Canadian province with a population of 1.4 million people; almost 70% of the Manitoba population resides in the capital city of Winnipeg. Manitoba often has the highest rates of chlamydia and gonorrhea nationally,^17^ and more recently reported the highest rates of infectious and congenital syphilis,^4^ and HIV.^18^ This study used a retrospective observational analysis utilizing CPL data housed at the Manitoba Centre for Health Policy (MCHP). Manitobans are provided universal healthcare through a single insurer (Manitoba Health), and all residents of Manitoba are assigned personal health identification numbers to track reimbursement to healthcare professionals.

### Syphilis Laboratory Testing and Algorithm Development

All syphilis testing in Manitoba is performed at CPL using a reverse-sequence serologic screening protocol. Serum specimens are initially screened using a chemiluminescent microparticle immunoassay (CMIA) that detects IgG and IgM antibodies to *Treponema pallidum*. A non-reactive CMIA specimen is reported as negative, whereas a reactive CMIA specimen proceeds to undergo non-treponemal testing using the Rapid Plasma Reagin (RPR) and/or Venereal Disease Research Laboratory (VDRL) tests. If the CMIA yields a borderline reactive result, or the CMIA is reactive and the RPR is negative, a second confirmatory non-treponemal test, the *T. pallidum* particle agglutination assay (TPPA), is performed. TPPA remains positive for life, so it cannot be relied on by itself for subsequent classifications after initial infection. Reactive RPR results are reported with a quantitative antibody titre to support clinical assessment and disease staging. Polymerase chain reaction (PCR) testing is also available for selected clinical specimens when direct detection of *T. pallidum* is indicated. As the sole provincial provider of syphilis testing, CPL maintains comprehensive longitudinal records of all syphilis testing performed in Manitoba, enabling individuals’ serologic histories to be tracked over time and facilitating identification of incident infections through seroconversion and changes in non-treponemal antibody titres.

The syphilis case-finding algorithm was developed based on the CPL reverse-sequence serologic screening protocol, the expertise of a co-author (DS) who is the Serology and Parasitology Scientist at CPL, consultations with public health nurses (PHNs) employed by the Winnipeg Regional Health Authority (WRHA), and two Master’s prepared students (SM and AE), one of whom is an STI nurse (AE). In Manitoba, as syphilis is an infection reportable to the Ministry of Health, PHNs are mandated to follow-up with individuals testing positive for syphilis and to perform investigations, in consultation with a Medical Officer of Health, to determine staging of infectious syphilis cases. In Winnipeg, the WRHA is the health authority responsible for providing this service. After staging is completed, all individuals deemed to have infectious syphilis are entered into an electronic surveillance database called the Public Health Information Management System (PHIMs) maintained by Manitoba Health.

Based on consultations, the case-finding algorithm categorized those testing for syphilis as: 1) New diagnosis (likely infectious); 2) New diagnosis (staging unknown); 3) Previous diagnosis; 4) Indeterminate; 5) Negative test result; and 6) Unable to determine status with algorithm. For the purposes of these analyses, “incident” syphilis cases were those who were categorized as “New diagnosis (likely infectious)” OR “New diagnosis (staging unknown)”.

Thus, although the algorithm was not designed to delineate the stages of infectious syphilis, it captures incident infections that are of public health importance. The syphilis case-finding algorithm was applied to all laboratory records, with the algorithm defined as follows (Figure 1): records with negative overall syphilis test results (CMIA non-reactive and/or PCR-negative) were classified as negative and excluded from further evaluation. For records with any positive result (whether by PCR, CMIA, RPR/VDRL, or TPPA test), PCR findings were assessed first. Individuals with a positive PCR result for *T. pallidum* were classified as having a *‘new diagnosis (likely infectious)’*, whereas those with a negative PCR result were classified as *‘new diagnosis (staging unknown)’*. Because PCR testing was available only for selected specimens, most records proceeded to serologic assessment. For records without PCR testing, CMIA results were evaluated. Specimens with non-reactive CMIA results were classified as *negative*. Among specimens with reactive CMIA results, subsequent classification depended on RPR/VDRL, TPPA, and prior testing history. Individuals with no prior syphilis testing history, or with only prior negative syphilis tests, were evaluated using TPPA results. A reactive TPPA result in the absence of prior testing was classified as a *‘new diagnosis (staging unknown)’*. Similarly, individuals with a prior negative syphilis test within the preceding year and a reactive TPPA result were classified as a *‘new diagnosis (likely infectious)’*. Individuals with a reactive TPPA result whose most recent negative syphilis result (based on the entire suite of PCR and/or serology-based tests) occurred more than one year previously were classified as a *‘new diagnosis (staging unknown)’*. Specimens with reactive CMIA but non-reactive TPPA results were classified as *‘indeterminate’*. For individuals with a documented history of prior positive syphilis result (by PCR/serology tests), current and previous non-treponemal titres were compared. RPR and VDRL titres were considered equivalent measures of non-treponemal activity. When the interval between the current and previous test suite was one year or less, a four-fold or greater increase in antibody titre (e.g., 1:2 to 1:8) was classified as a *‘new diagnosis (likely infectious)’*, whereas smaller fold changes were classified as a *‘previous diagnosis’*. When more than one year had elapsed between tests, a four-fold or greater increase in titre was classified as a *‘new diagnosis (staging unknown)’*, while smaller changes were classified as a *‘previous diagnosis’*.

**Figure 1:**
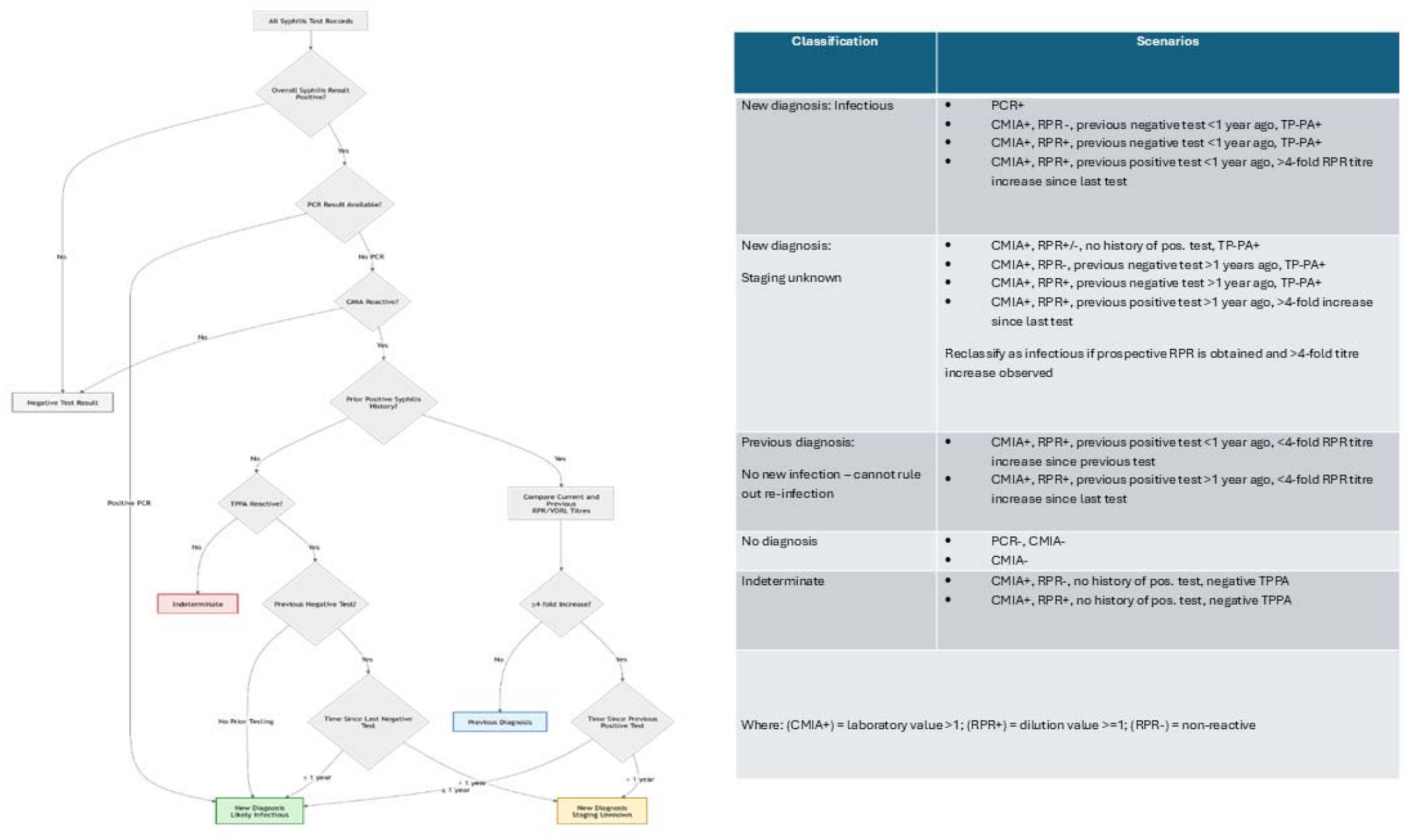
Schematic of Laboratory-Based Algorithm for Syphilis Cases.

### Outcome

Case counts and annual incidence of new syphilis diagnoses per 100,000 person-years (PY), 16 years old and over, referred to here as “incident” cases. Person-years were calculated using Manitoba Health registry data for each relevant population, with members of each population contributing person-years until a positive syphilis test, based on specimen collection date. PYs for those individuals with multiple infections were not calculated until 6 months had passed from the last positive test (based on specimen collection) if they were previously classified as an incident case, based on the laboratory algorithm.

### Validation Strategy

Individual-level surveillance data of infectious syphilis cases from PHIMS were not available for our analyses; thus, validation of the syphilis case-finding algorithm was through external epidemiologic consistency,^19^ comparing the algorithm-derived case counts to published surveillance data from Manitoba Health.^20^ Algorithm-defined case counts from 2019-2021 were used, years where these data were available from both Manitoba Health reports and MCHP. These comparator data offered newly diagnosed syphilis cases categorized as “infectious” versus “non-infectious”, as well as stratification by sex; “infectious” included primary, secondary and early latent stages, while “non-infectious” included late latent and tertiary stages. Manitoba Health reports did not contain stratification by age. Case counts for the purposes of validation included those individuals who were not registered at the time of diagnosis, while all rate calculations excluded those individuals, as it was not possible to calculate their person-time. Thus, validation case counts are higher than those used in rate calculations.

### Statistical Analysis

In addition to case counts, rates and 95% confidence intervals (95% CIs) of new diagnoses were calculated for the years 2013 to 2021; age group- and sex-specific rates were calculated. We also examined inequalities using area-level income quintiles (IQ) derived from Statistics Canada; IQ1 contained individuals living in areas with the lowest income quintiles, while IQ5 contained individuals in the highest income areas. Ethics approval was obtained from the Human Research Ethics Board at the University of Manitoba (HS25786 (H2022:390)).

## Results

### External Validation

From 2019-2021, the algorithm identified a total of 7,465 incident syphilis cases (Table 1), compared to 6,912 cases reported by Manitoba Health. A total of 2,484, 2,571, and 2,410 incident cases were identified between 2019 and 2021, respectively; surveillance data reported 2,207, 2,275, and 2,430 cases over the same years. Over this time-period, the algorithm reported 3,875 females (52.0%) and 3,590 males, for a female to male ratio of 1.08; Manitoba Health reported 3,542 females (51.3%) and 3,369 males, for a female to male ratio of 1.05. Over the validation time-period, the algorithm classified 47.8% (3,566/7,465) of incident cases as “New Diagnoses – likely infectious”, while Manitoba Health reported 86.8% (6,003/6,912) as “Infectious”.

**Table 1:** Comparison of Case Counts of New Syphilis Diagnoses (2019-2021): Lab-Based Algorithm and Manitoba Surveillance Data.

|  |  | **2019** |  |  | **2020** |  |  | **2021** |  |  |
|---|---|---|---|---|---|---|---|---|---|---|
| **Lab-Based Algorithm<sup>a</sup>** | **Sex** | **New Diagnoses - Infectious** | **New Diagnoses – Staging Unknown** | **Total** | **New Diagnoses - Infectious** | **New Diagnoses – Staging Unknown** | **Total** | **New Diagnoses - Infectious** | **New Diagnoses – Staging Unknown** | **Total** |
|  | Female | 682 | 593 | ***1,275*** | 735 | 595 | ***1,330*** | 634 | 636 | ***1,270*** |
|  | Male | 500 | 709 | ***1,209*** | 565 | 676 | ***1,241*** | 450 | 690 | ***1,140*** |
|  | **Total** | **1,182** | **1,302** | **2,484** | **1,300** | **1,271** | **2,571** | **1,084** | **1,326** | **2,410** |
| **Surveillance<sup>b</sup>** |  | **Infectious** | **Non-Infectious** | **Total** | **Infectious** | **Non-Infectious** | **Total** | **Infectious** | **Non-Infectious** | **Total** |
|  | Female | 987 | 126 | ***1,113*** | 986 | 168 | ***1,154*** | 1111 | 164 | ***1,275*** |
|  | Male | 968 | 126 | ***1,094*** | 966 | 155 | ***1,121*** | 985 | 169 | ***1,154*** |
|  | **Total** | **1,955** | **252** | **2,207** | **1,952** | **323** | **2,275** | **2,096** | **333** | **2,429** |

<sup>a</sup>16+ years and based on number of new positive samples (i.e., repeat infections) and NOT individuals; new diagnoses of syphilis from Manitoba Health surveillance include infectious (primary, secondary, and early latent) and non-infectious (late latent and tertiary) staging. Case counts include those not registered with Manitoba Health at time of diagnosis.
<sup>b</sup>https://www.gov.mb.ca/health/publichealth/surveillance/stbbi/index.html

### Epidemiological Patterns from Lab-Based Algorithm

Figure 2 shows the overall rates of incident syphilis, combining both “New diagnosis” categories (i.e., “Infectious” and “Unknown staging”) from 2013 to 2021; rates stratified by sex are also shown. Between 2013 and 2021, incident syphilis rose 41-fold, from 4.7 (95% CI: 3.9-6.3) per 100,000 PY to 208.3 (95% CI: 200.0-216.9) per 100,000 PY. Rates in males were 7.7 (95% CI: 5.6-10.5) per 100,000 PY in 2013, rising to 195.2 (95% CI: 183.8-207.2) per 100,000 PY in 2021. In comparison, female rates were 1.9 (95% CI: 1.0-3.5) per 100,000 PY in 2013 and 221.0 (95% CI: 209.1-233.7) per 100,000 PY in 2021. Between 2013-2015, the female to male ratio of case counts was 0.37 (150:399); by 2020-21, this ratio was 1.14 (2,546:2,236).

**Figure 2:**
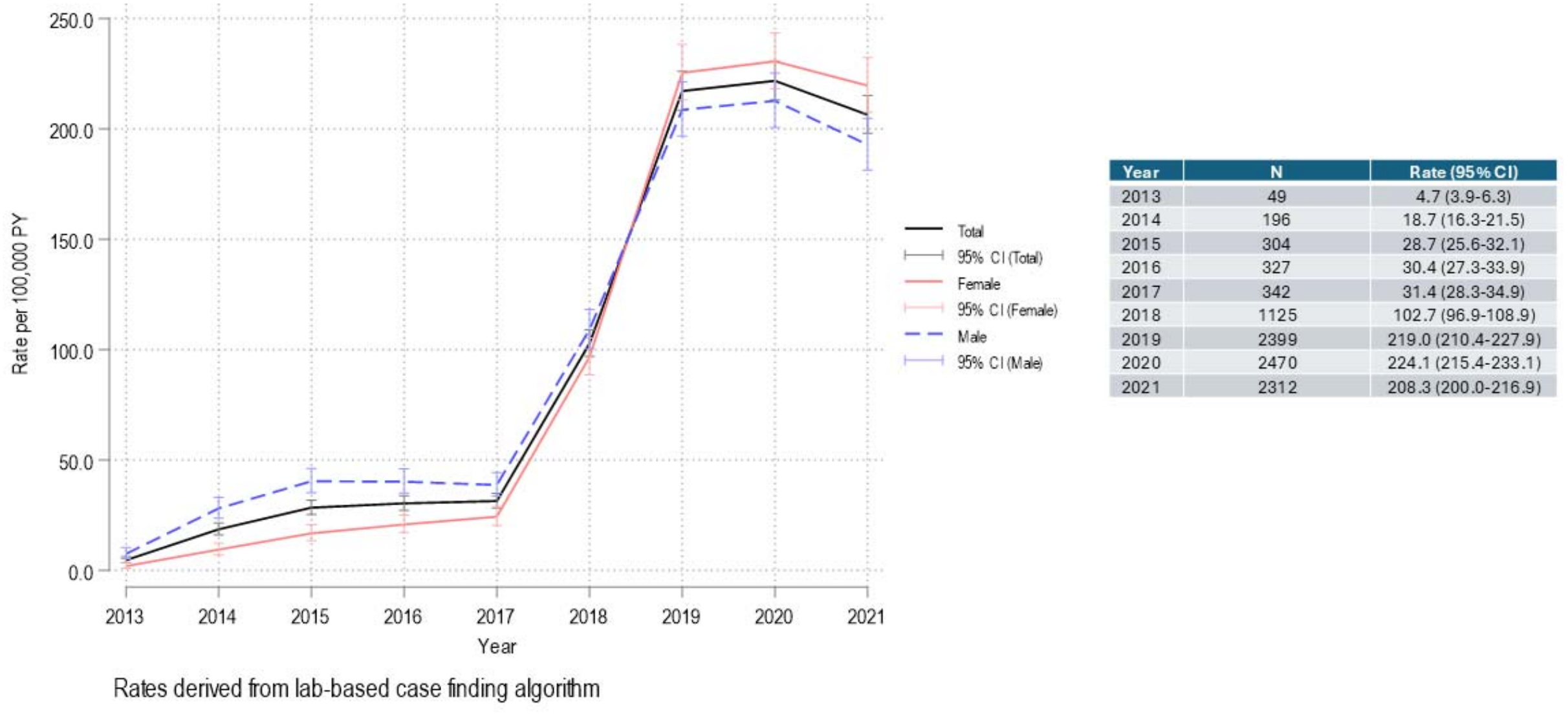
Rates of Incident Syphilis Cases per 100,000 Person-Years (PY) and 95% Confidence Intervals (95% CIs), Lab-Based Case-Detection Algorithm, by Year and Sex (2013-2021)^a^. ^a^16+ years and based on number of new positive samples (i.e., repeat infections) and NOT individuals; incident syphilis cases are those classified as “new diagnoses” and include cases “likely infectious” and “staging unknown” as adjudicated by the case-finding algorithm. Rate calculations <u>exclude</u> those not registered with Manitoba Health at time of diagnosis.

Figure 3 shows population pyramids displaying rates by age group, sex, and time-period. Over the course of the study, and among males, the highest age-specific rates changed from the 30-39 year age group in 2013-2015 to the 20-29 age group in 2020-2021. Among females, the 20-29 age group had the highest age-specific rates from 2016-2017 to the 2020-2021 time-period; in 2020-2021, the age-specific rate for those 16-19 years of age were over three times higher in females compared to males (407.9 vs. 131.6 per 100,000 PY). Mean age in females decreased from 39.4 years (median: 36, IQR: 28-48) in 2013-2015 to 28.8 years (median: 28, IQR: 23-43), while mean age in males decreased from 39.7 years (median: 38, IQR: 28-50) to 34.4 years (median: 32, IQR: 25-41).

**Figure 3:**
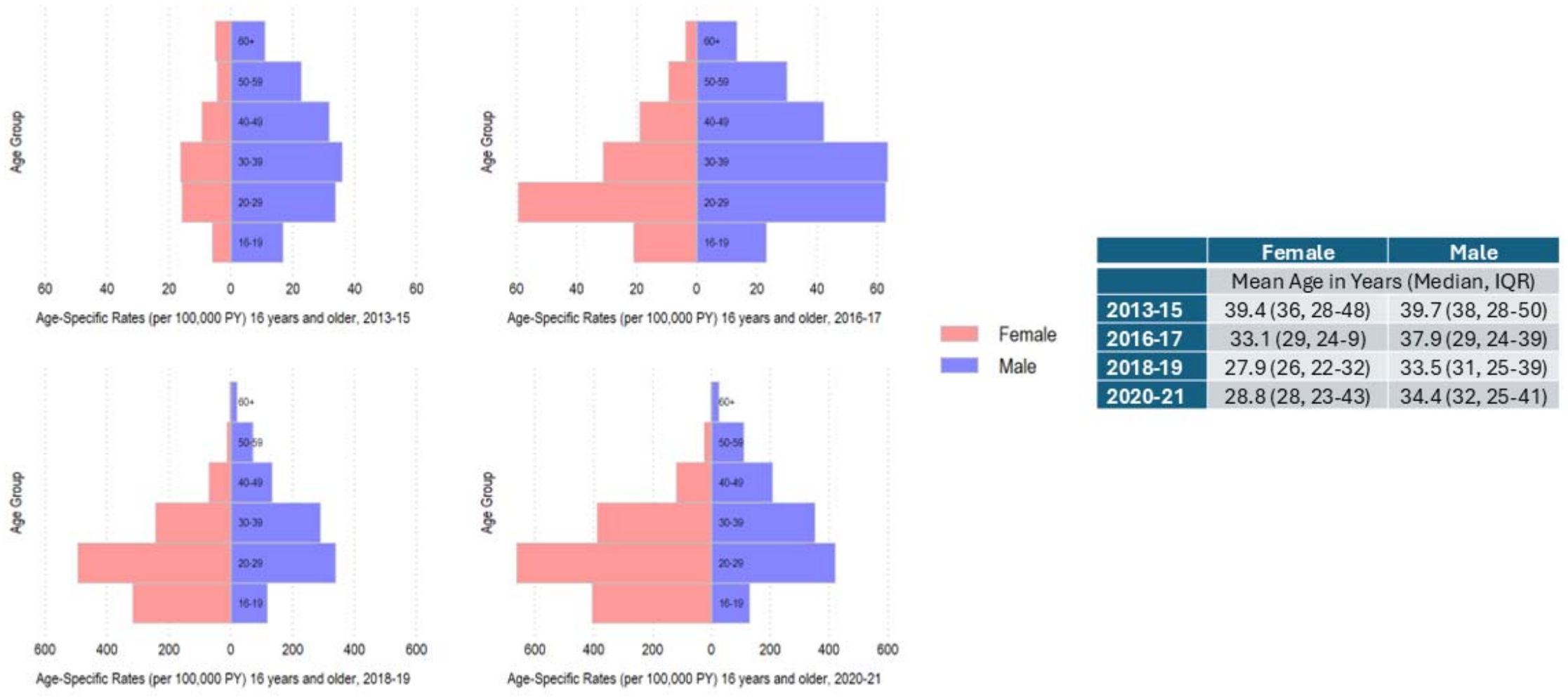
Age- and Sex-Based Population Pyramids, Rates of Incident Syphilis Cases, per 100,000 Person-Years (PY), by Time-period (2013-2021)^a^. ^a^16+ years and based on number of new positive samples (i.e., repeat infections) and NOT individuals; incident syphilis cases are those classified as “new diagnoses” and include cases “likely infectious” and “staging unknown” as adjudicated by the case-finding algorithm. Rate calculations <u>exclude</u> those not registered with Manitoba Health at time of diagnosis.

### Inequality Analyses

Supplemental Figure S1 shows rates by area-level income quintile, sex, and time-period. Those from areas in the lowest income quintile (IQ1) had the highest rates irrespective of sex and time-period. For example, in 2013-2015, the highest rate in males was among those from IQ1 areas (48.3 per 100,000 PY), compared to those from IQ5 (16.0 per 100,000 PY), or approximately three times higher. Similarly, among females and in the same time-period, the highest rate was among those from IQ1 (20.2 per 100,000 PY), compared to those from IQ5 (6.6 per 100,000 PY). The disparity in rates between IQ1 and IQ5 increased during the study period; by 2020-2021, the relative difference among males was ∼6.6 times (390.1 vs. 58.7 per 100,000 PY), while in females, the relative difference was over 10-fold (485.8 vs. 44.3 per 100,000 PY). Supplemental Tables S1-S5 contain additional analyses.

## Discussion

We developed and evaluated a population-based laboratory algorithm to identify incident syphilis cases using routinely collected provincial laboratory data. The algorithm generated estimates of incident syphilis that closely aligned with published surveillance data and reproduced key epidemiologic features of the Manitoba epidemic, including rapid increases in incidence, including among females, a decreasing male to female ratio, a younger age distribution among women diagnosed with syphilis, and inequalities by socio-economic gradient.^3^ Together, these findings provide evidence that the algorithm accurately identified incident infections at the population level and generated epidemiologically plausible estimates of disease burden. However, there was poor agreement between “Infectious” and “Non-Infectious” syphilis, as per Manitoba Health reports and the lab-based algorithm, suggesting that some refinements to the lab-based algorithm need to be made to delineate “Likely Infectious” and “Staging Unknown” for public health purposes.

A key contribution of this study is the development and external validation of the algorithm; in the absence of an individual-level gold standard dataset linking laboratory, clinical, and surveillance records, validation relied on assessing concordance between algorithm-derived estimates and independently collected surveillance data.¹¹ External epidemiologic consistency is a recognized approach in population health research and has been applied in disease surveillance,^19^ including studies of STI and HIV.^13^ The close correspondence observed between our laboratory-derived estimates and provincial surveillance data supports the validity of the algorithm.

### Comparison with Previous Literature

Relatively little research has evaluated methods for identifying syphilis cases using routinely collected healthcare data. Most published studies have relied on administrative or insurance claims databases and diagnostic coding algorithms;^21^ for example, studies from Japan have used ICD-based insurance claims data to identify syphilis cases and examine epidemiologic trends,^22^ while economic evaluations in the United States have estimated the costs associated with syphilis and congenital syphilis using administrative claims and ICD-based definitions.^23,24^ Although these approaches are valuable, administrative data are inherently limited for syphilis surveillance as diagnostic codes provide limited information regarding serologic status, treatment history, and disease stage. Consequently, distinguishing incident from prevalent infection can be challenging using ICD-diagnostic definitions alone.

The laboratory-based approach developed in this study addresses several of these limitations. By incorporating longitudinal serologic histories, including evidence of seroconversion and changes in non-treponemal titres, the algorithm more closely reflects the clinical and public health processes used to identify incident infections. This is particularly important for syphilis, where diagnosis and staging depend on interpretation of serial laboratory results over time rather than a single diagnostic test or administrative code.

### Strengths and Limitations

This study has several strengths. First, it utilized population-based laboratory data from the sole provider of syphilis testing in Manitoba, resulting in near-complete capture of syphilis testing and diagnoses. Second, longitudinal linkage of individual testing histories allowed assessment of seroconversion and changes in titre that would not be possible using cross-sectional data alone. Third, validation consisted of comparison with independently collected surveillance data and assessment of expected epidemiologic pattern.

Several limitations should be considered. First, individual-level validation against surveillance records or chart-reviewed clinical diagnoses was not possible. Although strong concordance with surveillance data supports validity at the population level, future studies linking laboratory data to surveillance databases or clinical records would permit formal estimation of sensitivity, specificity, and predictive value. Second, syphilis testing conducted outside Manitoba may not have been captured, potentially resulting in incomplete testing histories for a small number of individuals. Third, the algorithm was designed to identify incident infections and could not reliably distinguish among specific stages of infectious syphilis. Finally, the algorithm was developed within a centralized provincial laboratory system, and adaptation may be required in jurisdictions where testing is fragmented across multiple laboratories.

### Public Health Implications

Timely and accurate surveillance data are essential for responding to rapidly evolving epidemics. Recent increases in syphilis, congenital syphilis, homelessness, substance use, and other intersecting social and structural determinants of health have increased the need for surveillance systems capable of identifying emerging trends and socioeconomic inequities in near real time.^6,25,26^ The COVID-19 pandemic highlighted the importance of accessible epidemiologic data for informing public health decision-making and maintaining public trust;^27^ similar principles apply to contemporary STI epidemics, where timely information is needed to guide prevention strategies, allocate resources, engage impacted communities, and evaluate interventions.^28^

The availability of a validated laboratory-based case-finding algorithm creates opportunities to leverage Manitoba’s linked population-based data infrastructure to better understand determinants of syphilis infection and outcomes. In addition, this approach may facilitate evaluation of emerging prevention strategies, including doxycycline post-exposure prophylaxis (doxy-PEP),^29^ expanded prenatal screening policies,^15^ and other public health interventions designed to reduce syphilis transmission and congenital syphilis.

### Conclusions

We developed and validated a population-based laboratory algorithm for identifying incident syphilis infections using routinely collected provincial laboratory data. The algorithm generated estimates that were highly consistent with independently collected surveillance data and reproduced known epidemiologic patterns, supporting its validity as a surveillance tool. When linked to population-based administrative healthcare data, this approach provides a powerful platform for monitoring trends, evaluating interventions, and investigating inequities in the distribution of syphilis. Future work should validate algorithm classifications against individual-level surveillance and clinical data, evaluate algorithm performance when incorporating treatment data, and assess the transferability of this approach to other jurisdictions.

## Data Availability

Data are not available.

## Acknowledgements

“The authors acknowledge the Manitoba Centre for Health Policy for use of data contained in the Manitoba Population Research Data Repository under project #55932 (PHRPC#P2022-138). The results and conclusions are those of the authors and no official endorsement by the Manitoba Centre for Health Policy, Manitoba Health, or other data providers is intended or should be inferred. Data used in this study are from the Manitoba Population Research Data Repository housed at the Manitoba Centre for Health Policy, University of Manitoba and were derived from data provided by Manitoba Health.”

---

**Supplemental Figure S1:**
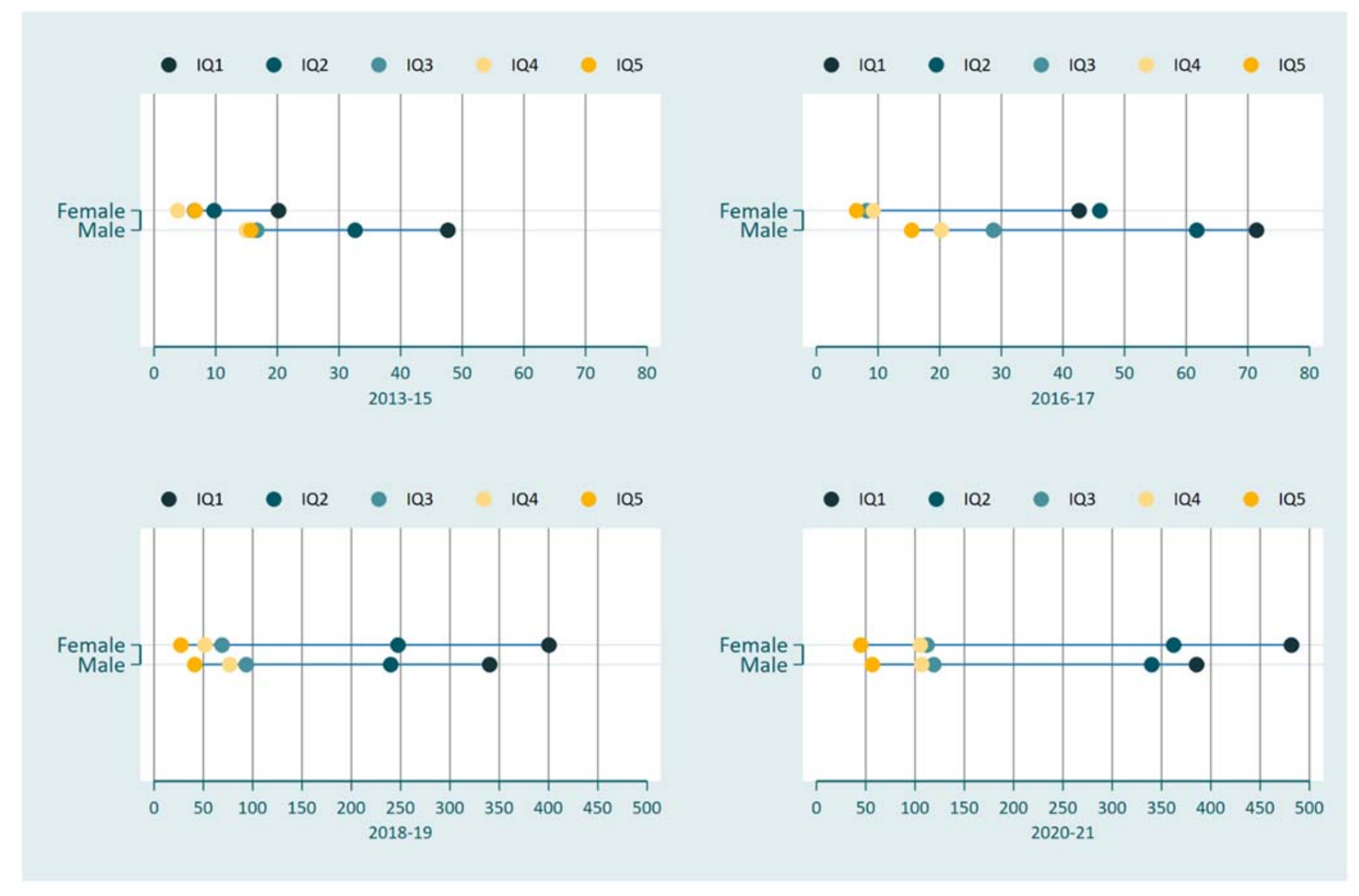
Inequality Analysis of Rates of Incident Syphilis Cases, per 100,000 Person-Years (PY), by Time Period and Sex.

